# Brainstem-centered white matter structure and functional alterations in autism spectrum disorder

**DOI:** 10.64898/2026.12.15.26370532

**Authors:** Dariush Ebrahimi, Jackson Hedegaard, Emily P. Lowell, Marjorie G. Cloninger, Emily N. Neger, Yuexuan Wu, William Consagra, Svetlana V. Shinkareva, Rutvik H. Desai, Zhiqiang Sha

## Abstract

Autism spectrum disorder (ASD) is a neurodevelopmental condition marked by difficulties in language processing, social communication, along with restricted and repetitive behaviors. Beyond these core behavioral features, individuals with ASD show altered autonomic function. Yet, the contribution of the brainstem remains unclear. Here, we used multimodal neuroimaging data from 375 youth aged 8-20 years, including 162 cases and 213 neurotypical controls, to investigate structural and functional alterations of brainstem white matter in individuals with ASD. Voxel-based morphometry was first used to identify regional differences in brainstem white matter volume. Regions showing significant structural alterations were then used as seeds for resting-state white matter functional connectivity analysis. We further examined the clinical relevance of altered connectivity using ASD symptom measures, characterized the cognitive functions of affected cortical regions using 14,371 studies from Neurosynth, and tested whether ASD-related connectivity patterns were spatially related to positron emission tomography-derived maps of major neuromodulatory systems obtained from 642 healthy individuals. We found that ASD was associated with greater white matter volume in the midbrain and medulla. The midbrain region showed greater functional connectivity with distributed cortical regions, including the lateral temporal, insular, and visual cortices. Midbrain-temporal functional coupling was associated with variation in ASD clinical symptoms. The regions involving altered midbrain connectivity were especially involved in sensory, perceptual, motor, and language-related processes. In addition, the spatial pattern of ASD-related brainstem connectivity was associated with serotonergic, dopaminergic, and noradrenergic chemoarchitecture. Together, these findings suggest that altered brainstem structure and its cortical coupling may contribute to the autonomic and interoceptive alterations observed in ASD. More broadly, this work highlights a brainstem-centered component of brain-body interaction through which internal bodily states may be integrated with cortical systems supporting perception and communication in ASD.

## Introduction

Autism spectrum disorder (ASD) is a neurodevelopmental condition characterized by persistent difficulties in social communication and language processing, as well as restricted and repetitive behaviors^1–3^. Beyond these core behavioral features, individuals with ASD also show a range of physiological alterations involving multiple organ systems^4,5^, such as altered heart rate variability^6^, respiratory rhythm abnormalities^7,8^, and other autonomic-related functions such as thermoregulation^9^ and sweating. Gastrointestinal symptoms including constipation, diarrhea, and abdominal pain^10–12^ are also present in about half of autistic individuals. Although these physiological features are heterogeneous, many of these symptoms are regulated by the autonomic nervous system, suggesting that altered autonomic regulation contributes to the broader clinical presentation of ASD. The brainstem plays a central role in autonomic regulation and consists of three major components: the midbrain, pons, and medulla^13^. The nucleus tractus solitarius and nucleus ambiguous in the medulla receive visceral sensory signals from the body and relay neural signals to the periaqueductal gray in the midbrain via the locus coeruleus in the pons^14,15^. Together, these brainstem regions are connected with higher-order brain structures such as the hypothalamus, amygdala, hippocampus, thalamus, insula, and anterior cingulate cortex^16,17^. These interconnected regions form the central autonomic network, which links internal bodily states with interoceptive processing^16^. However, the structural and functional organization of the brainstem in individuals with ASD is still unclear.

Early structural MRI studies indicated altered brainstem volumes in children with ASD, although findings have varied across studies^18–21^. For example, a study of 22 children with ASD reported reduced brainstem gray matter volume, which was also related to sensory abnormalities, but found no significant difference in brainstem white matter volume^18^. Functional neuroimaging studies have also provided evidence of altered brainstem-cortical communication^22–25^. A functional MRI (fMRI) study using the locus coeruleus and ventral tegmental area as seeds found altered connectivity with temporal, visual, and thalamic regions in 86 children with ASD, with some connectivity changes related to repetitive behaviors^26^. However, these studies included relatively small samples, or analyzed a small number of predefined anatomical regions, making it difficult to identify spatially specific abnormalities. Functional studies have similarly focused on selected brainstem nuclei or predefined regions of interest, rather than examining connectivity across the whole brain. These factors limit investigations into the structural and functional organization of the brainstem in ASD.

Neuroanatomical studies showed that many small nuclei are distributed in the dorsal and tegmental portions of the brainstem, whereas extensive ascending and descending white matter pathways traverse much of the brainstem^27–29^. These pathways carry visceral signals between the brainstem and higher-order regions, providing an anatomical basis for communication between the body and cortical processing^30^. For decades, fMRI studies focused primarily on gray matter^31^, and much of our understanding of altered brain function in neurodevelopmental disorders has been based on gray matter activity^32–34^. Even though diffusion MRI provided evidence that white matter pathways involving the brainstem are altered in ASD^35,36^, little is known about whether these structural pathways also show disrupted functional coupling with the rest of the brain. Increasing studies showed that functional fluctuations can be reliably detected in white matter during both rest and task performance^37–40^. Multimodal investigations indicate that white matter functional connectivity (FC) aligns with electrophysiological connectivity, and is constrained by underlying fiber tracts^41^, suggesting that these signals may reflect coordinated neural activity and metabolic demands along axonal pathways. Despite these advances, it remains unknown whether ASD is linked to altered functional communication between brainstem white matter and cortical systems.

The brainstem is also a major source of several neurotransmitter systems^42–44^. For example, neurons in the substantia nigra and ventral tegmental area of the midbrain release dopamine^44,45^. Serotonergic neurons are concentrated in the raphe nuclei across the brainstem^42^. Through these widespread projections, brainstem neurotransmitter systems can modulate cortical excitability, arousal, and behavior^43,46^. Molecular imaging studies suggest that several of these neurotransmitter systems are altered in ASD^47^. Alterations in dopamine receptors have also been reported in cortical and striatal regions, although findings across studies remain inconsistent^48–50^. Together, these findings point to changes in the neurochemical microenvironment of the autistic brain. However, it remains unclear whether the spatial organization of chemoarchitecture can explain the FC variability observed in ASD. Linking FC changes to brain-wide neurotransmitter distributions may therefore provide insights into the neurochemical mechanisms underlying brainstem connectomics.

To address these gaps, we used multimodal neuroimaging data to characterize structural and functional alterations of the brainstem in youth with ASD. Given the developmental heterogeneity of ASD, we focused on youth aged 8-20 years. First, we used structural T1w data from ABIDE^51^ to identify voxel-wise white matter volumetric changes within the brainstem. Second, we used resting-state (r)fMRI from ABIDE^51^ to examine whether structurally altered brainstem regions showed disrupted white matter FC with cortical and subcortical regions in youth with ASD. Third, we tested whether the altered connectivity could explain variation in clinical symptoms across different dimensions of the autistic phenotype. Fourth, to better understand the cognitive signatures of the affected brain regions, we used the Neurosynth database^52^ to annotate them based on large-scale task-based fMRI meta-analytic maps. Finally, using neurotransmitter maps derived from positron emission tomography (PET) molecular imaging data^53^, we tested whether ASD-related FC depends on the underlying chemoarchitecture. Together, these analyses provide an integrated framework to understand how brainstem-centered circuits are altered in ASD.

## Material and methods

### Participants

We obtained the neuroimaging data from the ABIDE consortium^51^. This dataset provides 539 individuals with ASD and 573 age-matched neurotypical controls from 17 international sites, with their respective T1w data, rfMRI data, and clinical phenotypes^51^. ASD diagnoses were confirmed at each site according to DSM-IV criteria, based on clinical judgment, standardized diagnostic instruments (ADOS^54^ and/or ADI-R^55^), or a combination of both. To investigate structural and functional alterations of the brainstem in children and adolescents with ASD, we included only individuals aged 8-20 years who had both structural and functional neuroimaging data. Structural and functional images were quality controlled separately before further analysis. For structural MRI, T1w images were first visually inspected by two independent raters. Individuals were excluded if the images showed severe head motion, incomplete coverage of the brainstem, poor image quality, or artifacts. After preprocessing with CAT12^56^, we further assessed image quality using the Image Quality Rating generated by CAT12^56^. The Image Quality Rating combines information on image noise, bias, and spatial resolution into a single summary score, with lower values indicating better image quality. Individuals with an Image Quality Rating greater than 2.8 were excluded^57,58^. For rfMRI, we first excluded individuals whose images did not provide full coverage of the brainstem or motor cortex. Two independent raters then visually inspected the functional images, and individuals were excluded if the data showed severe ghosting, signal dropout, or spatial distortion. After rfMRI preprocessing, individuals with severe head motion, defined as translation greater than 3-mm or rotation greater than 3°, were also excluded. Only individuals whose structural and functional data both passed all quality-control steps were included in the final analysis. The full quality-control procedure is shown in Supplementary Figure 1.

### rfMRI preprocessing

rfMRI data were preprocessed using fMRIPrep^59^. For each individual, a skull-stripped reference image was generated, and rigid-body head motion relative to this reference was estimated using FSL mcflirt^60^. T1w underwent bias-field correction, skull-stripping, and tissue segmentation. The bias-corrected T1w was nonlinearly normalized to Montreal Neurological Institute (MNI) space. The reference image was then co-registered to the individual’s T1-weighted image using boundary-based registration with six degrees of freedom^61^. The preprocessed time series were then resampled to standard MNI space. The fMRIPrep outputs were further postprocessed using XCP-D^62^. Before nuisance regression, the time series were despiked using 3dDespike^63^ to reduce the influence of transient signal outliers. We then regressed 32 nuisance variables from the rfMRI data, including the six rigid-body motion parameters, global signal, and mean cerebrospinal fluid signal, together with their temporal derivatives, squared terms, and squared temporal derivatives. The mean white matter signal was not included as a nuisance regressor because white matter BOLD signals were the focus of the white matter FC analyses. The time series and nuisance regressors were band-pass filtered to retain frequencies between 0.01 and 0.10 Hz, followed by nuisance regression. The denoised rfMRI data were then spatially smoothed using a 6-mm full-width at half-maximum 3D Gaussian kernel.

### Voxel-based morphometry (VBM) analysis

We used the CAT12 toolbox^56^ to test voxel-wise white matter volumetric changes in the brainstem. Specifically, T1w images were denoised using a spatially adaptive nonlocal means filter^64^, corrected for bias, and affine registered before undergoing an initial unified segmentation^65^. The resulting output was further refined through skull stripping and parcellation into right and left hemispheres, subcortical areas, ventricles, and cerebellum. Local intensity transformations were applied to correct for hyperintensities, followed by an adaptive maximum a posteriori segmentation to classify tissues^66^. Furthermore, partial volume estimation was applied to estimate the fractions of mixed tissues at the tissue boundary^67^. The white matter maps were then spatially normalized to the MNI standard space using the registration procedure implemented in SPM and modulated using the Jacobian determinants of the deformation fields^68^, and spatially smoothed using a 6-mm full-width at half-maximum 3D Gaussian kernel for voxel-wise VBM analyses. VBM analyses were limited to the brainstem white matter using a brainstem segmentation mask from Freesurfer^69^, including the medulla, pons and midbrain. To reduce site-related effects while preserving age, sex, and ASD-related effects, the white matter volume maps were harmonized using ComBatLS^70^. This tool is a recently developed harmonization method that extends conventional ComBat^71,72^ by modeling both site-related shifts in the mean and differences in variance, while preserving meaningful biological variation. Voxel-wise differences in brainstem white matter volume were tested using a general linear model implemented in FSL Randomise^60^, with age, quadratic age, sex, and total intracranial volume (TIV) included as covariates. Statistical inference was based on 10,000 permutations with three-dimensional threshold-free cluster enhancement, controlling for family-wise error (FWE) at p<0.05.

### Voxel-wise brainstem FC

For each cluster showing a significant group difference in the VBM analysis, we extracted the mean time series across all voxels within the cluster and used it as a seed for voxel-wise FC analysis. Pearson correlation coefficients were calculated between the seed time series and the time series of each grey matter voxel across the cerebral cortex and subcortical regions. The resulting correlation coefficients were transformed into Fisher’s z-scores. Similar to the VBM analysis, the connectivity maps were harmonized across sites using ComBatLS^70^. Group differences in FC were then tested separately for each seed using a general linear model in FSL Randomise^60^, with age, quadratic age, sex, and TIV included as covariates. Statistical inference was based on 10,000 permutations with t3D threshold-free cluster enhancement, controlling for FWE at p<0.05.

### Associations with autism symptomatology

To assess the clinical relevance of ASD-related FC alterations, we tested associations between altered FC and clinical symptom measures (including module 3 of ADOS^54^ and ADI-R^55^) within the ASD group. For each significant cluster identified in the FC analysis, we extracted the mean time series across all voxels within the cluster and calculated its Pearson correlation with the mean time series of the corresponding brainstem seed. The resulting correlation coefficients were transformed to Fisher’s z-scores, and the seed-to-cluster FC values were harmonized across sites using ComBatLS^70^. Only clinical measures available in at least 30 individuals with ASD were included in the analysis. This threshold was chosen to avoid unstable correlation estimates from very small samples while retaining a broad range of clinical measures. We first examined the associations of each FC measure with the total scores of the ADOS^54^, while adjusting for age, quadratic age, sex, and TIV. The total scores provide overall measures of ASD symptom across multiple domains, such as communication and social interaction. We then tested associations with domain-specific scores to determine whether altered connectivity was related to distinct clinical dimensions, including social interaction subscore, communication subscore, restricted and repetitive behaviors subscore, while adjusting for the same set of covariates. Significance was determined using a Bonferroni-corrected of p<0.05, with correction applied across all clinical correlations.

### Cognitive annotations

To characterize the cognitive functions associated with brain regions showing altered FC in ASD, we performed functional decoding using the Neurosynth database^52^. All significant FC clusters were combined into a single mask in MNI standard space and submitted to the Neurosynth decoder^52^. Neurosynth^52^ is a large-scale meta-analytic platform that links brain activation patterns to cognitive and clinical terms based on findings from 14,371 task-based fMRI studies. The input mask was first used to generate a co-activation map based on studies reporting activation within the masked regions. This co-activation map was then spatially correlated with 1,307 term-specific meta-analytic maps in the Neurosynth database. The resulting correlation coefficients indicate the degree of similarity between the co-activation patterns of the identified regions and the activation pattern associated with each term, rather than statistical significance of these associations. We reported only cognitive and disorder-related terms with correlation coefficients greater than 0.5. Anatomical, nonspecific (e.g., “task”), and redundant terms (e.g., “word” and “words”) were excluded.

### Neurochemical annotations

To characterize the chemoarchitecture underlying altered brainstem-cortical FC, we tested the spatial correspondence between ASD-related FC maps and PET-derived neurotransmitter maps. We used previously published molecular imaging maps derived from PET data across 697 healthy individuals^53^, covering 10 unique neurotransmitter receptors, receptor-binding sites, and transporters. We focused on three major neuromodulatory systems with prominent brainstem origins, including serotonin, dopamine, and norepinephrine. In some cases, more than one tracer map was available for the same neurotransmitter. For each brainstem seed showing significant ASD-related FC alterations, the unthresholded case-control FC map was spatially correlated with each neurotransmitter map using Pearson correlation. Because neuroimaging maps show substantial spatial autocorrelation, we assessed significance using BrainSMASH^73^, which generates spatially constrained surrogate maps that preserve the spatial autocorrelation of the original brain map while disrupting its anatomical correspondence with the comparison map. For each spatial association, 10,000 surrogate maps were generated to construct an empirical null distribution of correlation coefficients. The observed correlation coefficient was then compared with this null distribution to obtain a spatial-autocorrelation-corrected empirical p-value. We used false discovery rate (FDR) to control multiple comparisons across neurotransmitter maps (p<0.05).

### Sensitivity analysis

To examine the robustness of our findings, we performed additional sensitivity analyses to assess the potential effects of cognitive ability and head motion. First, to account for potential group differences in general cognitive ability, we repeated the VBM analyses with full-scale IQ as an additional covariate in the general linear model. Full-scale IQ scores were available from the ABIDE^51^. For the FC analyses, we similarly repeated the analyses for the clusters identified in the primary VBM analysis, while additionally adjusting for full-scale IQ to determine whether the observed group differences in connectivity remained significant. Second, we examined whether our FC findings were robust to individual differences in head motion. Framewise displacement^74^ provides a simple summary of volume-to-volume head motion and is widely used to quantify motion-related effects in fMRI data^75^. For each individual, framewise displacement^74^ was calculated for each rfMRI volume and then averaged across all volumes to obtain a mean framewise displacement. We then repeated the FC analyses with mean framewise displacement included as an additional covariate in the general linear model.

## Results

### Sample characteristics

After image quality control, 375 individuals were included in the final analyses, including 162 individuals with ASD and 213 neurotypical controls (Supplementary Figure 1). The ASD group included a higher proportion of males than the control group (ASD: 86%, controls: 77%, p=0.02). No significant group differences were observed in age (ASD: 14.19±2.91, controls: 13.73±2.95, p=0.13) or TIV (ASD: 1613.69±268.21, controls: 1617.49±312.06, p=0.90). Full-scale IQ was statistically significantly lower in the ASD group than in the control group (ASD: 104.40±15.92, controls: 109.29±12.65, p=0.002, Supplementary Table 1).

### Altered brainstem white matter volume in ASD

We first carried out a VBM analysis to identify localized alterations in brainstem white matter volume. After ComBatLS harmonization, voxel-wise variance attributable to site was significantly lower compared with that before harmonization, indicating that site-related effects were well controlled prior to subsequent analyses (t=235.41, p<0.001, Supplementary Figure 2). We found greater white matter volume across the entire brainstem in individuals with ASD compared with neurotypical controls (Supplementary Figure 3). Two spatially distinct clusters survived whole-brainstem correction. The first cluster was located in the midbrain and contained 2,360 voxels, with the peak effect at MNI coordinates [7, −28, −3] (t=3.30, p_FWE_=0.02, Figure 1A). The second cluster was located in the medulla and contained 1,281 voxels, with the peak at [6, −36, −61] (t=4.11, p_FWE_=0.01, Figure 1A). No significant white matter volume differences were detected in the pons, and no brainstem regions showed significantly lower white matter volume in youth with ASD relative to controls. Interestingly, both significant clusters extended bilaterally across the brainstem, suggesting that the observed white matter volume alterations were not strongly lateralized. To illustrate significant between-group difference in brainstem, we extracted the mean white matter volume across voxels within each significant cluster for each individual and plotted the resulting values by group (Figure 1B).

**Figure 1.**
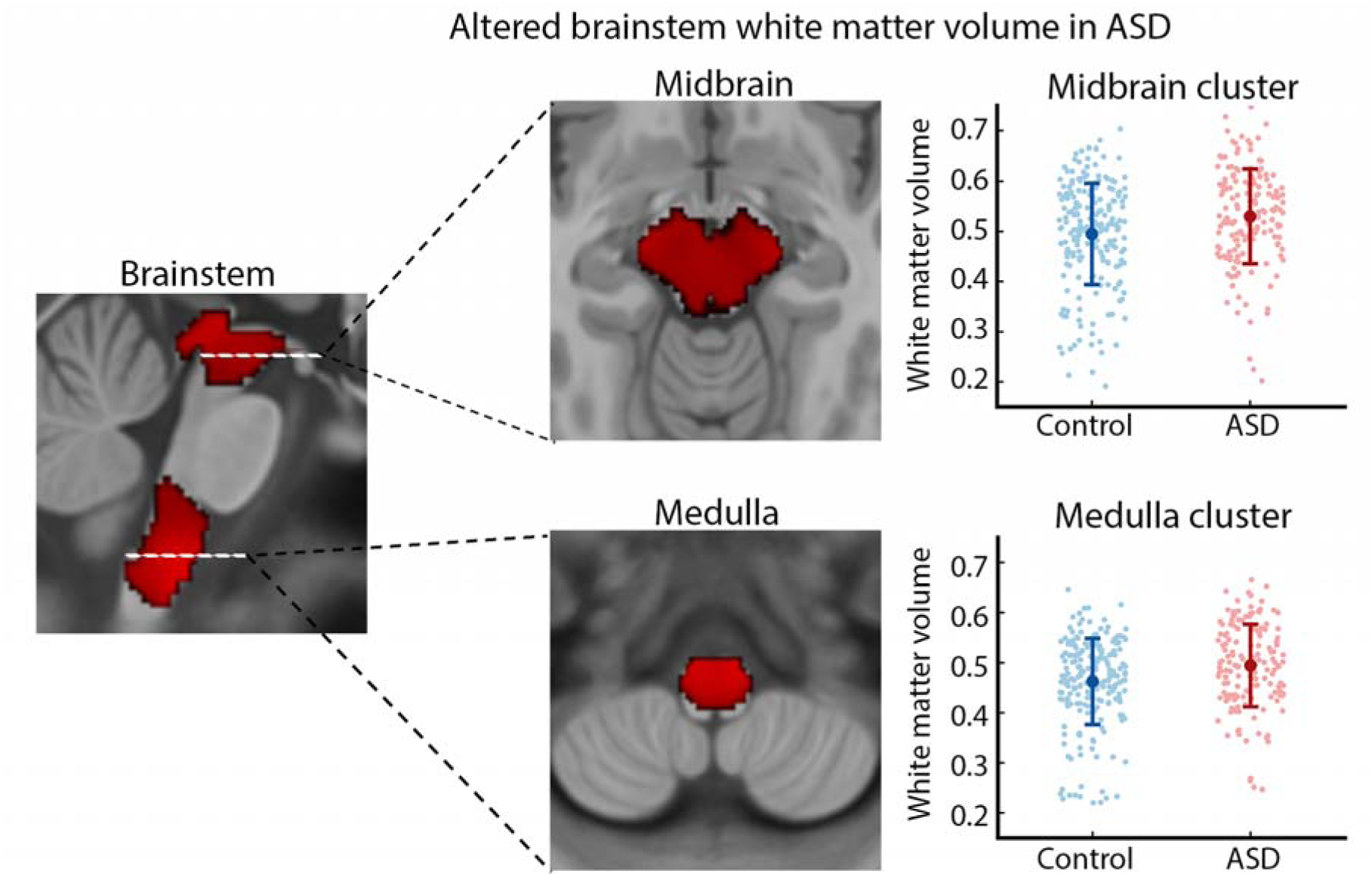
Brainstem white matter alterations in individuals with ASD. VBM identified two clusters showing significantly greater white matter volume in youth with ASD relative to neurotypical controls, located in the midbrain and medulla. Scatter plots showed individual-level brainstem white matter values for the ASD and neurotypical groups. For visualization of the between-group differences, white matter volume values were averaged across all voxels within each significant cluster for each individual. Each small dot represents an individual. Large circles indicate group means, and error bars represent standard deviations.

### Altered brainstem FC in ASD

To examine whether structurally altered brainstem white matter regions showed abnormal functional communication with the rest of the brain, we used the VBM-identified clusters as seeds for whole-brain functional connectivity analyses. For the midbrain cluster, the group-averaged connectivity maps showed widespread positive and negative midbrain connectivity across bilateral cortical and subcortical regions in both the ASD and neurotypical control groups. Positive connectivity was observed in several regions, including the insula, anterior cingulate cortex, posterior cingulate cortex, medial temporal regions, hippocampus, and thalamus (Supplementary Figure 4A). In contrast, negative connectivity was mainly observed in the dorsolateral prefrontal cortex, parietal cortex, visual cortex, and inferior temporal cortex (Supplementary Figure 4A). After controlling for FWE with 3D threshold-free cluster enhancement, individuals with ASD showed significantly greater midbrain FC than controls in the left ventrolateral prefrontal cortex, left temporal pole, left insula, bilateral superior temporal cortex, and bilateral visual cortex (Figure 2 and Supplementary Table 2). We also performed the same analysis for the medulla cluster. The group-averaged connectivity maps also showed widespread FC between the medulla and cortical and subcortical regions in both groups. Positive connectivity was mainly observed in motor cortex, insular, medial temporal cortex, and thalamus (Supplementary Figure 4B), whereas negative connectivity was primarily found in dorsolateral prefrontal cortex, parietal cortex, and the lateral temporal cortex (Supplementary Figure 4B). However, no significant between-group differences in medulla survived correction for multiple comparisons.

**Figure 2.**
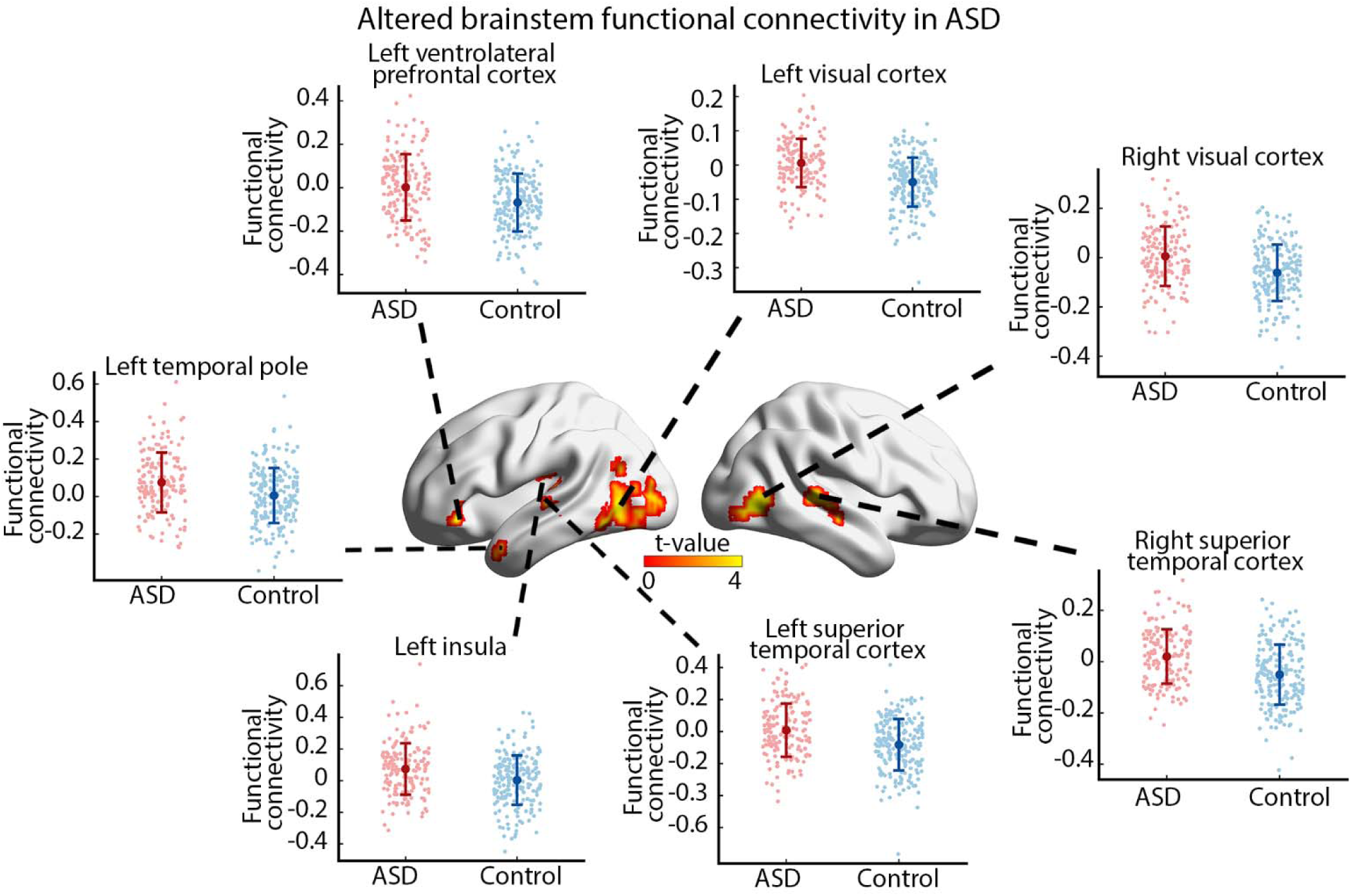
Altered midbrain-cortical functional connectivity in ASD. The midbrain seed showed significantly greater FC in individuals with ASD than in neurotypical controls with distributed cortical regions, including the lateral temporal cortex, insula, and visual cortex (p_FWE_<0.05). Colors indicate spatial distribution of t-statistic. Bar plots show between-group differences in FC for each significant cortical cluster. For each cluster, the mean time series across all voxels within the cluster was correlated with the mean time series of the midbrain seed to estimate seed-to-cluster FC. Each small dot represents an individual. Large circles indicate group means, and error bars represent standard deviations.

### Cognitive annotations of regions showing altered midbrain FC in youth with ASD

To characterize the cognitive functions associated with brain regions showing altered FC in individuals with ASD, we performed functional decoding using Neurosynth. The seven clusters were combined into a single binary mask and used to query the Neurosynth database, which includes 14,371 task-based fMRI studies (see “Material and methods” and Figure 3A). A brain-wide co-activation map (Figure 3B) was generated for this mask, based on all functional maps in the database. There were 11 term-based correlations (r>0.50) with the co-activation map (Figure 3C and Supplementary Table 3). The strongest term was “visual” (r=0.71). Four terms were primarily related to language-related cognitive functions, including “reading” (r=0.59), “characters” (r=0.57), “word” (r=0.54), and “languages” (r=0.50, Supplementary Table 3). Another four terms were related to perceptual integration, including “object” (r=0.66), “perceptual” (r=0.64), “selective” (r=0.60), and “gestures” (r=0.58, Supplementary Table 3).

**Figure 3.**
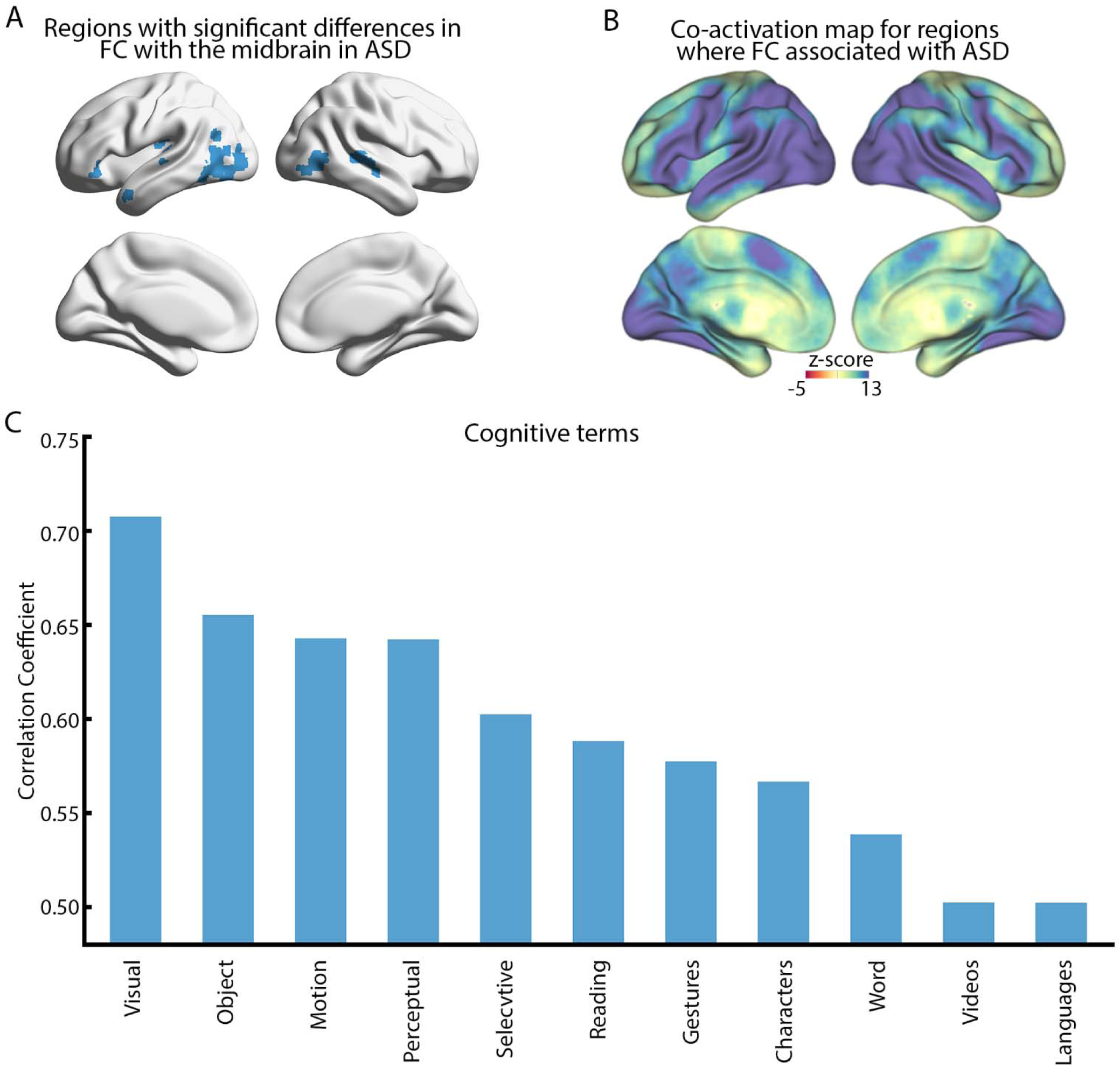
Cognitive annotation of cortical regions showing altered midbrain connectivity in youth with ASD. (A) Cortical regions showing significant ASD-related differences in FC with the midbrain were combined into a single mask for functional decoding. (B) Neurosynth-derived whole-brain co-activation map associated with the combined mask. Colors indicate co-activation z-scores. (C) Cognitive terms showing the strongest spatial correspondence with the co-activation map. Only cognitive terms with correlation coefficients greater than 0.50 are shown after excluding anatomical, nonspecific, and redundant terms.

### Associations between brainstem-cortical connectivity and autism symptomatology

To evaluate the clinical relevance of altered brainstem-cortical FC, we examined whether connectivity differences were associated with variation in overall ASD symptom and specific clinical domains. Within the ASD group, we found FC between the midbrain and left superior temporal cortex was significantly negatively correlated with the ADOS total score (N=80, r=−0.42, p=1.65×10^−4^, Figure 4A and Supplementary Tables 4 and 5). FC between the midbrain and right superior temporal cortex was significantly negatively associated with the ADOS total score (N=80, r=−0.34, p=2.63×10^−3^, Figure 4B and Supplementary Tables 4 and 5). When individual symptom domains were examined, we found FC between the midbrain and left superior temporal cortex was significantly negatively correlated with the Gotham social affect score (N=86, r=−0.38, p=3.63×10^−4^, Figure 4A and Supplementary Tables 4 and 5) and social score (N=80, r=−0.45, p=4.90×10^−4^, Figure 4A and Supplementary Tables 4 and 5). We also found FC between the midbrain and right superior temporal cortex was significantly negatively correlated with the Gotham social affect score (N=86, r=−0.40, p=1.71×10^−4^, Figure 4B and Supplementary Tables 4 and 5) and communication score (N=80, r=−0.39, p=5.56×10^−4^, Figure 4B and Supplementary Tables 4 and 5).

**Figure 4.**
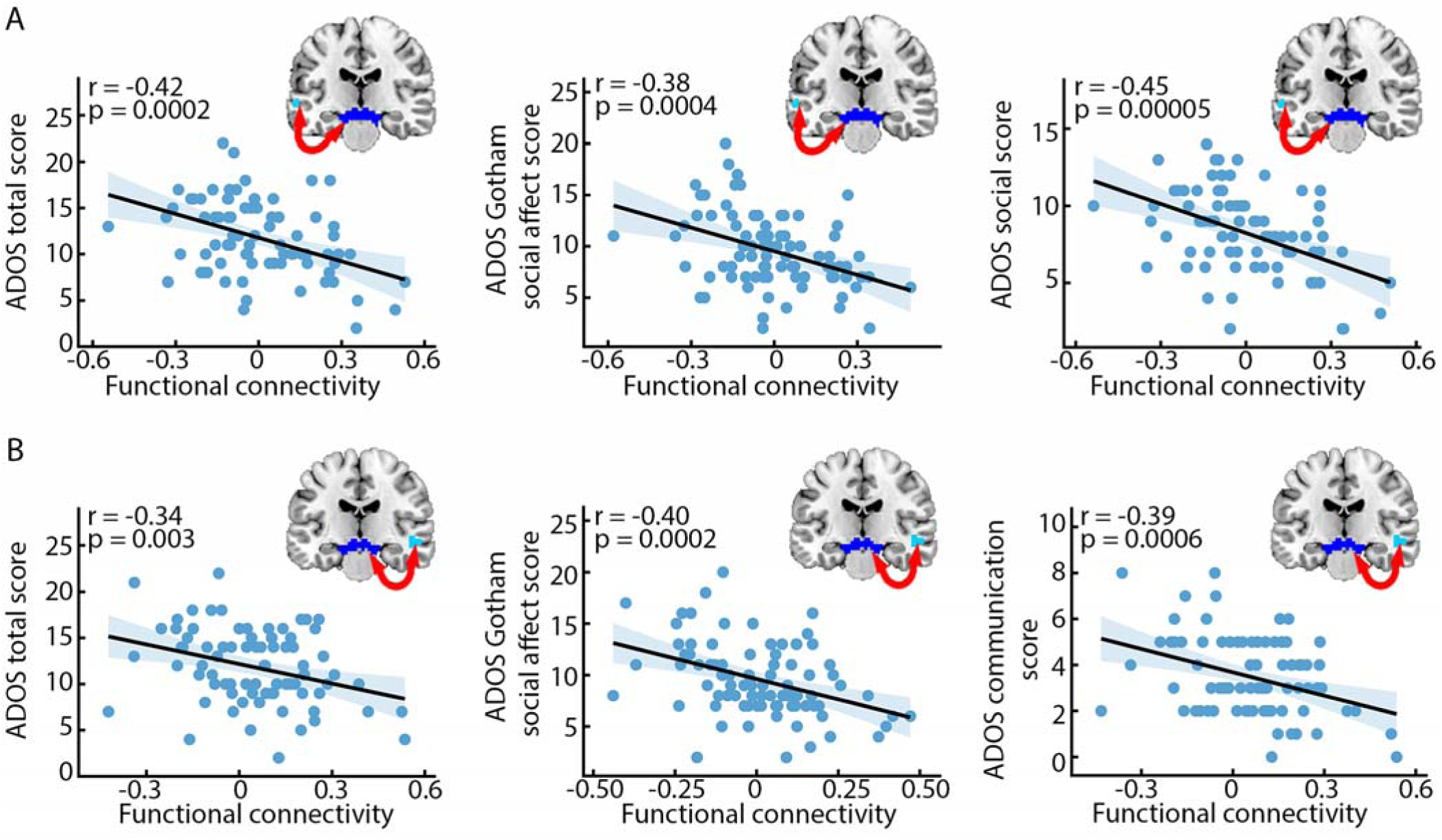
Associations between midbrain-cortical connectivity and autism symptoms. (A) Association of FC between the midbrain and left superior temporal cortex with ADOS total score, Gotham social affect score and social score. (B) Association of FC between the midbrain and right superior temporal cortex with ADOS total score, Gotham social affect score and communication score.

### Chemoarchitecture underlying altered brainstem FC

To characterize the neurochemical expressions associated with altered brainstem FC in youth with ASD, we examined the spatial correspondence between voxel-wise FC group differences and 10 normative neurotransmitter receptor/transporter density maps, across three neurotransmitter systems (Supplementary Table 6). We found midbrain FC map was significantly positively associated with neurotransmitter density maps in serotonin (serotonin transporter [5-HTT], r=0.07, p_Brainsmash_=7.20×10^−3^, Figure 5 and Supplementary Table 6), dopamine (dopamine D2 receptor [D2], r=0.15, p_Brainsmash_=4.90×10^−3^, Figure 5 and Supplementary Table 6), and norepinephrine (norepinephrine transporter [NET], r=0.18, p_Brainsmash_=1.40×10^−3^, Figure 5 and Supplementary Table 6).

**Figure 5.**
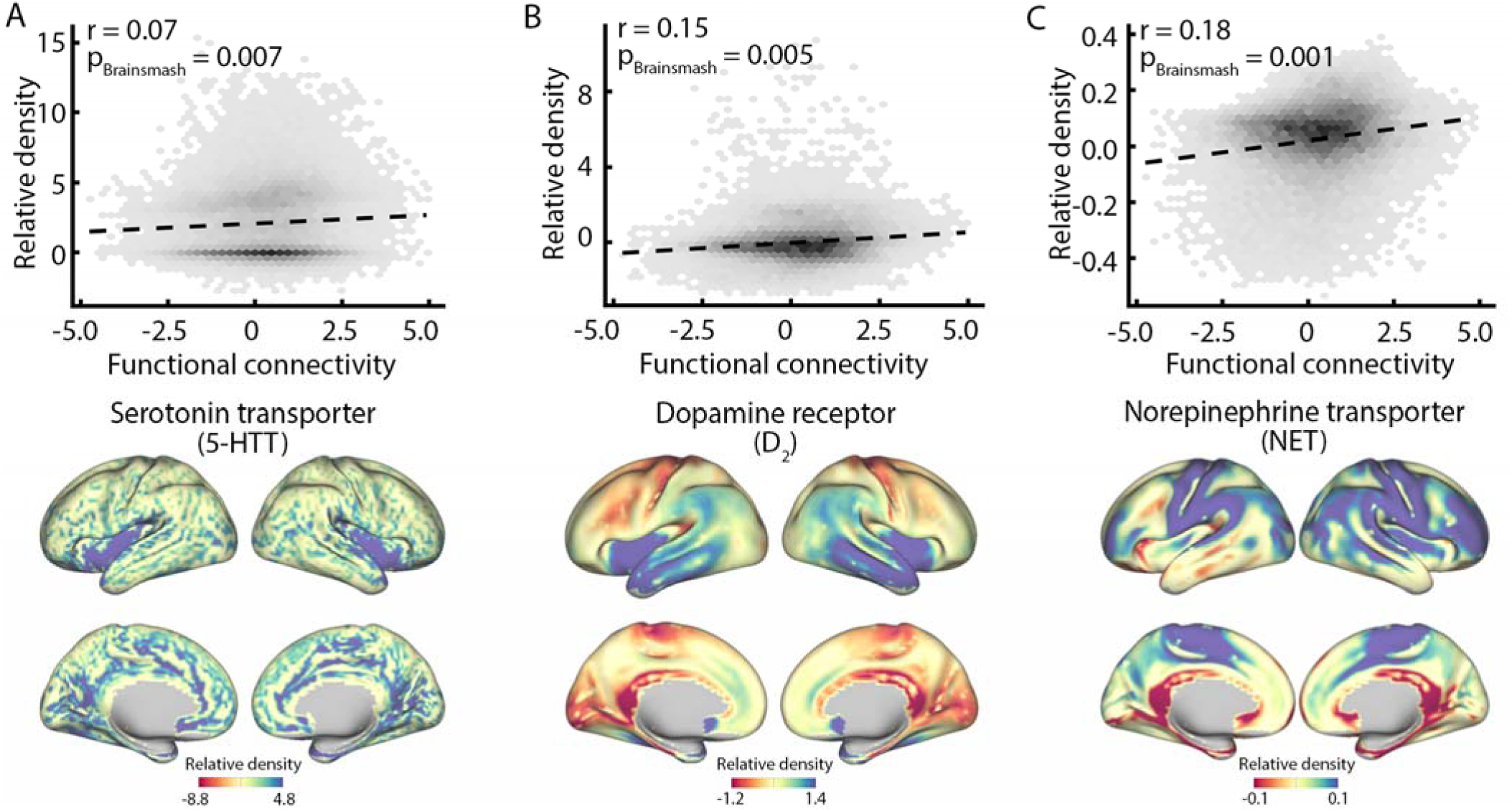
Spatial associations between ASD-related midbrain functional connectivity and neurotransmitter distributions. Spatial correlations were examined between the ASD-related midbrain FC map and PET-derived maps of (A) serotonin transporter (5-HTT), (B) dopamine D2 receptor (D2), and (C) norepinephrine transporter (NET). In the upper panel, scatter-density plots show the spatial correlations, with the dashed lines indicating the fitted linear trends. The lower panel shows cortical surface views of the corresponding normative neurotransmitter distributions.

### Sensitivity analysis

To examine the robustness of our findings, we performed additional sensitivity analyses. After controlling for full-scale IQ, individuals with ASD remain showing greater brainstem white matter volume than neurotypical controls. The significant cluster surviving FWE correction extended across multiple brainstem regions, including the midbrain, posterior pons, and medulla, and the result remained significant after FDR correction (Supplementary Figure 5 and Supplementary Tables 7-9). Similarly, after adjusting for IQ, the ASD-related pattern of midbrain FC was largely reproduced, with greater connectivity in ASD involving the lateral temporal cortex, occipital cortex, insula, and ventrolateral prefrontal cortex (Supplementary Figure 6). Second, after including mean framewise displacement, the main pattern of midbrain hyperconnectivity in ASD remained evident after this adjustment, with significantly greater connectivity involving the ventrolateral prefrontal cortex, visual cortex, and lateral temporal cortex (Supplementary Figure 7 and Supplementary Table 10). Together, these results suggest that the primary brainstem structural and functional findings were not driven by IQ or head motion effect.

## Discussion

In this study, we used multimodal neuroimaging data to examine structural and functional alterations of the brainstem in youth with ASD. We first identified greater white matter volume in the midbrain and medulla in individuals with ASD. Using these structurally altered regions as seeds, we found that the midbrain showed greater FC with cortical regions in individuals with ASD, including the lateral temporal cortex, insula, occipital cortex, and ventrolateral prefrontal cortex. Functional annotation further showed that the cortical regions with altered medulla connectivity were mainly linked to visual, perceptual, motor, and language-related processes. Among these altered FC, midbrain connectivity with superior temporal cortex was significantly associated with ADOS total score and two domains involving communication and social affect. Finally, the spatial pattern of ASD-related midbrain FC was positively related to the distributions of serotonergic, dopaminergic, and noradrenergic markers. These findings suggest that ASD-related changes in the brainstem extend beyond local structural differences and are linked to widespread cortical communication, clinical symptoms, cognitive function, and the underlying neurochemical architecture. Taken together, our study provides a multiscale framework for understanding how disruptions in autonomic nervous system may contribute to the complex etiology of ASD.

### Altered brainstem white matter structure in youth with ASD

We found significantly greater white matter volume in the midbrain and medulla in individuals with ASD, whereas no significant group difference was found in the pons. This pattern suggests that white matter alterations in the autistic brainstem are regionally specific, rather than reflecting a uniform enlargement of the entire brainstem. Previous MRI studies reported a similarly disrupted anatomical pattern in the brainstem^19,76^, although the direction of the structural differences varies^23,77,78^. These studies point to a differential involvement of the midbrain and medulla relative to the pons. This regional specificity suggests that different brainstem subregions may follow distinct developmental trajectories in individuals with ASD. The preferential involvement of the midbrain and medulla is particularly important given the large number of ascending and descending pathways that pass through these regions^27–29^. The midbrain includes the cerebral peduncles, medial and lateral lemnisci, and the ascending anterolateral pathways^29,79,80^. The medulla contains the corticospinal fibers, medial lemniscus, and ascending sensory pathways^29,80^. Therefore, altered white matter volume in these regions has the potential to reflect changes in several long-range systems rather than changes in a single pathway.

The higher white matter volume may reflect differences in several biological properties, including axonal number, myelination, oligodendrocyte development, fiber organization, extracellular space, and tissue water content^81–83^. Changes in any combination of these factors can alter the white matter volume. Therefore, our findings support evidence of atypical white matter development in the brainstem. However, we would require complementary measures such as myelin-sensitive imaging^84^ or histological data to determine the cellular basis of this difference. There is a prevailing hypothesis regarding the etiology of ASD, indicating that brain growth is accelerated during early stages of life in autistic children, followed by a slowing or alteration of the normal developmental trajectory later in childhood^85–87^. Early MRI studies reported increases in both cerebral gray matter and white matter, indicating that early enlargement is not restricted to cortical gray matter alone^87^. Our work contributed to the development of the early brain-overgrowth model of ASD. However, the absence of significant differences in the pons suggests that this overgrowth may not affect all brainstem regions equally.

The involvement of the brainstem in ASD may also have implications for autonomic regulation. Individuals with ASD primarily present with social-communication difficulties and restricted or repetitive behaviors^1–3^. However, a wide range of autonomic dysfunctions have also been reported, including heart rate variability, atypical respiratory and sudomotor regulation, and a high prevalence of gastrointestinal symptoms^4,5,10^. The brainstem occupies a central position in the autonomic regulation system. Visceral afferent signals from the cardiovascular, respiratory, and gastrointestinal systems all reach the brainstem. The nuclei in the brainstem interact with hypothalamic regions and participate in ascending pathways that convey information about the body to brain regions^29,79,80^. Therefore, autonomic processing depends on continuous bidirectional signaling between the body, brainstem, and forebrain^30^. Altered autonomic processing has increasingly been discussed as one component of ASD, although both behavioral and neurobiological findings remain heterogeneous^4,5^. Within this framework, the altered white matter volume in the brainstem may be relevant to altered brain-body communication in ASD. The white matter pathways connecting autonomic brainstem nuclei provide routes through which visceral information reaches higher-order brain regions, and through which cortical and subcortical systems regulate autonomic output. Atypical development of these pathways could alter the coordination of communication between central nervous systems and peripheral organs. Depending on the pathways involved, they could contribute to differences across cardiovascular, respiratory, gastrointestinal, and other homeostatic systems in ASD. Our findings provide a potential anatomical link between brainstem and the broad range of autonomic and interoceptive disruptions reported in ASD.

### Altered functional brainstem-cortical coupling in ASD

Beyond the structural alterations, we found that the midbrain showed greater FC with cortical regions in individuals with ASD, including the lateral temporal cortex, insula, and visual cortex. These findings are important because previous fMRI studies have treated white matter signals as noise signals. Increasing evidence indicates that functional fluctuations can be reliably detected in white matter at rest and during task engagement^37–40^. Moreover, white matter FC is not randomly distributed, but is constrained by the underlying physiological pathways^41^. These observations support the view that white matter functional signals contain physiologically meaningful information related to communication across brain regions. Thus, greater FC may reflect altered functional coordination between pathways traversing the midbrain and the cortical systems with which these pathways interact in ASD.

The cortical alterations also provide further clues to their possible functional significance. The midbrain is a hub region in ascending sensory pathways, in which the inferior colliculus is a site for the auditory system, while the superior colliculus integrates perception processing^88–91^. The greater coupling with lateral temporal and visual cortex is consistent with altered communication between the ascending midbrain pathways and cortical sensory systems in ASD, aligning with clinical symptoms involving multisensory processing. Previous resting-state fMRI studies have also shown higher connectivity within sensory systems, and between subcortical and cortical sensory regions^92–94^. Such hyperconnectivity has been proposed to reflect atypical filtering or integration of incoming sensory information. Our findings extend these studies by suggesting that altered sensory coupling in ASD may involve not only cortical and thalamocortical networks, but also functional signals arising from white matter pathways within the brainstem. In this context, greater midbrain-cortical coupling may indicate that sensory information carried through lower-level pathways is coordinated differently with cortical systems in ASD.

The involvement of the lateral temporal cortices is also very important because these regions contribute to auditory, language processing^95,96^, and the domains closely related to the core clinical features of ASD. Language processing depends on a distributed system: acoustic information is transformed through the auditory brainstem and midbrain before reaching thalamic and temporal cortical systems^96–98^. Thus, altered coupling between the midbrain and the lateral temporal cortices may represent one component of a broader disturbance in the coordination of early sensory processing with higher-order communication systems. Our results are consistent with previous evidence of atypical auditory brainstem responses and with the research findings showing altered functional organization of language networks in ASD.

The increased connectivity with the insula provides a complementary perspective. The insula plays a central role in integrating information about the internal state of the body with sensory, emotional, and cognitive information^15,99–101^. Posterior insular regions are closely involved in representations of visceral and somatic signals, whereas more the anterior regions integrate these signals with salience, subjective awareness, and higher-order cognition^99,101^. Therefore, brainstem and insula regions situate different levels of a broader interoceptive system. Signals related to visceral state are processed within the brainstem and transmitted through ascending pathways to thalamic and cortical regions, including the insula. Thus, altered midbrain-insula connectivity may reflect changes in the functional coordination between ascending pathways carrying information related to body states and cortical systems that integrate this information into conscious perception and behavior. These findings reflect, to some extent, the etiology of ASD because differences in interoceptive processing have increasingly been recognized in individuals with ASD^102,103^, such as hypo/hypersensitivity or unusual interest in sensory aspects of the environment. Studies of ASD have implicated brainstem and insula as potential sites of altered interoceptive processing^19,104,105^. The insula is also a core component of the salience network and helps integrate internal bodily signals with information from the external environment^101^. Therefore, changes in the functional coupling between brainstem and the insula may represent altered integration of interoceptive information, rather than a functional disruption confined to either sensory or autonomic processing alone in ASD. However, since the present study did not include direct physiological measures, this explanation would be considered as a possible mechanism, rather than a direct demonstration of altered interoception.

Although greater white matter volume was identified in the midbrain and medulla in ASD, we did not find significant FC differences in the medulla seed. The midbrain is at the interface of ascending sensory, arousal, neuromodulatory, and higher-order subcortical systems, providing several routes through which alterations in white matter organization could be expressed as changes in widespread cortical coupling^80,106,107^. In contrast, many pathways within the medulla are more directly involved in visceral, cardiorespiratory, and basic homeostatic regulation. As such, their functional consequences may be expressed through intermediate brainstem and subcortical structures, rather than through detectable direct coupling with the cerebral cortex in white matter organization could be expressed as changes in widespread cortical coupling^80,106,107^. Thus, the weak difference in the functional coupling between the medulla and cortical regions in ASD supports some degree of regional specificity in the functional consequences of brainstem structural alterations.

### Neurochemical architecture of altered brainstem-cortical connectivity

The spatial organization of altered midbrain-cortical connectivity was aligned with serotonergic, dopaminergic, and noradrenergic molecular maps. This suggests that the functional abnormalities identified in ASD are not randomly distributed across the cortex, but rather preferentially constrained to the regions shaped by major ascending neuromodulatory systems. Although these neurotransmitters arise from different brainstem nuclei, the convergence of all three systems points to a broader neuromodulatory context for the altered midbrain-cortical coupling observed in individuals with ASD.

In neurotypical individuals, serotonin, mainly secreted by raphe nuclei throughout the brainstem, is known to modulate auditory responses according to behavioral state and context, which may be important for processing socially and linguistically relevant sounds^46,108^. Dopamine, predominantly released by nuclei in the midbrain, affects the salience and behavioral relevance of sensory information, and contributes to plasticity within auditory and association cortex^46,109^. Norepinephrine, primarily arising from the locus coeruleus, further regulates cortical responsiveness by modulating arousal and incoming sensory signals^43,46^. The lateral temporal cortex is therefore positioned at the intersection of sensory, language, and social-perceptual processing, while also receiving strong neuromodulatory influence. The observed spatial correspondence suggests that the brainstem-temporal dysconnectivity in youth with ASD may preferentially involve cortical regions that are sensitive to changes in neuromodulatory state. This is also consistent with previous molecular imaging studies reporting disruptions in serotonergic and dopaminergic systems in individuals with ASD, including changes in transporter or receptor availability in temporal, cortical, and subcortical regions^50,110^. These findings have been linked to social communication, repetitive behavior, and altered FC. Our results extend previous work by showing that ASD-related connectivity alterations are spatially aligned with the distribution of multiple neurotransmitter systems. Rather than pointing to a single chemoarchitecture, the combined associations with serotonin, dopamine, and norepinephrine suggest that altered brainstem-cortical communication may occur within a broader neurochemical microenvironment shaped by several interacting neuromodulatory systems.

## Limitations

Several limitations should be considered when interpreting these findings. First, although the increased brainstem white matter volume observed in youth with ASD is broadly consistent with the brain overgrowth hypothesis, the current data was cross-sectional and cannot determine whether these differences reflect early overgrowth, delayed maturation, or another developmental process. Longitudinal scans will be needed to clarify the developmental trajectories underlying these structural differences. Second, although brainstem alterations may be relevant to the autonomic dysfunction reported in individuals with ASD, the present study did not include direct measures of autonomic physiology. White matter volume and FC alone cannot establish impaired autonomic regulation. Future studies combining neuroimaging with physiological measures such as heart rate variability, respiration, and electrodermal activity, will be important for testing this hypothesis more directly. Third, the brainstem contains many small nuclei, densely packed fiber pathways, and complex vascular structures, making it especially challenging to study with conventional MRI^27,111,112^. Because the present study used the MRI data acquired at 3T, the spatial resolution was limited for resolving small brainstem structures and their specific pathways. Higher-resolution multimodal imaging, particularly at 7T, may provide a more detailed view of brainstem organization and its role in ASD. Fourth, the PET-derived neurotransmitter maps were obtained from independent normative samples^53^. Thus, the observed spatial associations do not demonstrate altered neurotransmitter concentrations or receptor availability in youth with ASD. Rather, they show that ASD-related functional dysconnectivity overlaps with cortical regions characterized by particular neuromodulatory profiles. These findings might be interpreted as molecular annotation of the connectivity pattern. Finally, the present study was restricted to youth, and individuals with ASD had relatively high intellectual functioning. Thus, our sample may not fully represent the broader ASD population, given the considerable heterogeneity in developmental stages and intellectual abilities across individuals with ASD. It remains unclear whether the observed structural and functional alterations of the brainstem can be generalized to individuals at other developmental stages or those with lower intellectual functioning.

## Conclusions

Our study provides multimodal evidence that the brainstem is involved in the neurobiology of ASD at structural, functional, and molecular levels. We identified regionally specific increases in white matter volume within the midbrain and medulla, together with altered functional coupling between midbrain and distributed cortical systems involved in sensory, interoceptive, and communicative processing. Some of these connectivity changes were related to clinical symptoms and showed spatial correspondence with serotonergic, dopaminergic, and noradrenergic architectures. Together, these findings suggest that brainstem white matter disruptions in ASD are not isolated structural changes but may form part of a broader disruption in the pathways linking internal bodily states with cortical processing and behavior. This work highlights the brainstem as an important, but still understudied, component of distributed brain-body networks in ASD.

## Data Availability

https://github.com/zshalab/asd_brainstem

## Code availability

This study used openly available software and codes, specifically fMRIPrep (https://fmriprep.org/en/stable/), XCP-D (https://xcp-d.readthedocs.io/en/latest/), and CAT12 (https://neuro-jena.github.io/cat/). Code is available on Github (<u>zshalab/asd_brainstem</u>).

## Acknowledgements

The research was supported by an ASPIRE grant (135800-26-74637) from the University of South Carolina.

